# A Relational Framework for Evaluating Comfort, Dignity, and Safety During Technology-Assisted Transfers in Older Adults: Development and Appraisal by Interest Holders

**DOI:** 10.64898/2026.11.27.26369155

**Authors:** Nathalie Todam Nguepnang, Karine Toupin-April, Martin Bilodeau, Jeffrey Jutai

**Author notes:** Corresponding Author: Nathalie Todam Nguepnang.

## Abstract

**Background:** Comfort, dignity and safety are widely recognized as indicators of care quality in technology-assisted transfers involving older adults. However, despite their frequent interaction during transfer experiences, these concepts are generally studied and measured separately. No existing framework explicitly integrates comfort, dignity and safety within a single relational framework informed by interest-holder perspectives. Such a framework is needed to provide shared definitions and observable indicators on which staff training, quality improvement, equipment selection and future measurement tools can be based.

**Objective:** To develop a relational framework for evaluating comfort, dignity and safety during technology-assisted transfers involving older adults, and to examine interest holders’ appraisal of the relevance and applicability of its domains and sub-dimensions.

**Methods:** A sequential exploratory mixed-methods design was used. In Phase 1, the framework was developed from a qualitative study with 15 older adults (individual interviews) and 15 healthcare professionals (four focus groups), analyzed using reflexive thematic analysis; the relationships among the three concepts were summarized in a relational pathway diagram. In Phase 2, 14 interest holders (healthcare professionals, family caregivers and one resident) rated each domain and sub-dimension of the framework on a 9-point scale and provided written feedback on its applicability, limitations and use in practice.

**Results:** Thirty participants took part in Phase 1 and 14 in Phase 2. Phase 1 findings supported the conceptualization of comfort, dignity and safety as interdependent relational dimensions of technology-assisted transfers. The preliminary framework comprised three domains, seven sub-dimensions described by observable indicators, and relational pathways linking communication, trust, comfort, dignity and safety. In Phase 2, all domains and sub-dimensions met the predefined agreement criteria (median ≥ 7; IQR ≤ 2). Safety received the strongest support, whereas dignity-related sub-dimensions showed greater variability. Written feedback highlighted conditions that may affect the use of the framework in practice, including staffing, residents’ cognitive impairment, equipment readiness, care transitions and tensions between autonomy and safety.

**Conclusions:** This study developed a relational framework that brings comfort, dignity and safety together as interconnected dimensions of technology-assisted transfers, and interest holders considered its domains and sub-dimensions relevant. The framework is not a measurement tool. It provides a common basis for developing measurement tools and interventions, guiding staff training and quality improvement, and supporting transfer practices that respect older adults’ preferences and values.

## Introduction

In healthcare facilities such as long-term care, rehabilitation and continuing care settings, technology-assisted transfers represent common mobility-related activities. They play a vital role in enabling participation in everyday activities, preventing immobility-related complications, and facilitating access to personal care, rehabilitation, and social engagement (Brown & Flood, 2013; Engst et al., 2005; Lee & Rempel, 2020). Many older adults living with mobility limitations rely on transfer devices that are operated by healthcare professionals. Because these professionals handle both the device and the person, they are a critical part of the transfer experience (Lagerlund et al., 2022; Mitzner et al., 2018; Thunborg et al., 2015; Wångblad et al., 2009).

Transfers are moments of heightened vulnerability. The older adult is lifted, exposed and dependent on another person and on a device, and may feel reassured or, on the contrary, afraid, embarrassed or no longer in control (Tranvåg et al., 2013; Wångblad et al., 2009). Comfort, dignity and safety are therefore widely recognized as indicators of care quality in these situations. Yet the quality of a transfer does not depend on the device alone. It also depends on communication, the relationship with the caregiver, the caregiver’s competence, the environment and organizational practices (Belzil & Vézina, 2015; Latimer, 2018; Tranvåg et al., 2013).

However, three gaps limit how these concepts can be evaluated. The first concerns their definition. A recent scoping review of the technology-assisted transfer literature showed that comfort, dignity and safety were conceptualized unevenly and studied as separate outcomes rather than as dimensions of the same experience (Todam Nguepnang et al., under review). Comfort is mostly described through nursing theory (Kolcaba, 2003), dignity through ethical and qualitative work (Jacobson, 2007; Webster & Bryan, 2009), and safety through injury and incident data. In the absence of shared definitions, each setting may understand and assess these concepts in its own way.

The second gap concerns their measurement. In the same review, safety was assessed with biomechanical measures, incident data and structured observation, and comfort mainly with self-report scales. Dignity, in contrast, was examined almost only through qualitative accounts and consensus statements, and no study used a transfer-specific instrument with published psychometric evidence (Todam Nguepnang et al., under review). Evaluations of transfer equipment have also focused mainly on staff, through musculoskeletal load and injury rates (Fray & Davis, 2024; Teeple et al., 2017). The experience of the person being transferred therefore remains largely unassessed.

The third gap concerns the relationships among the three concepts. In practice, they influence one another. A transfer may be technically safe yet experienced as uncomfortable or undignified. Efforts to maximize safety may restrict autonomy, and efficiency pressures may compromise dignity (Evans et al., 2018; Mortensen et al., 2024). Conversely, trust and clear communication may increase both perceived comfort and perceived safety (Birkhäuer et al., 2017; Lagerlund et al., 2022; Wångblad et al., 2009). When the concepts are evaluated separately, these tensions and trade-offs go unnoticed. To our knowledge, however, no published framework describes how comfort, dignity and safety relate to one another during technology-assisted transfers.

A framework is needed to address these gaps before any measurement tool can be developed. In this study, a framework refers to a structured set of shared definitions, domains, sub-dimensions and indicators, together with the relationships among them. Domains are the main components of each concept, and sub-dimensions are its distinct aspects. Indicators are observable or reported elements that make each sub-dimension assessable, such as explaining each step before moving the person. A framework is not a measurement instrument. It provides the conceptual basis on which instruments, training content and quality indicators can later be built. The framework does not determine who should assess a transfer or how. Its indicators may be observed by staff or by a third party, or reported by the person being transferred, and these choices will depend on the tools developed from it.

This framework needs to be relational in two senses. First, it must describe how comfort, dignity and safety relate to one another, so that they can be considered together in a single framework rather than in three separate ones. Second, it must take into account the interactions among the older adult, the healthcare professional, the device and the organization, since relational and sociotechnical perspectives show that care outcomes emerge from such interactions (Carayon et al., 2020; McCormack & McCance, 2017). It also needs to be developed and appraised with the people concerned. Involving them helps ensure that research addresses questions and outcomes that matter to them, and that its results are relevant and usable in practice (Brett et al., 2014).

The framework is intended for long-term care, rehabilitation and continuing care settings where older adults are transferred with lifts, sit-to-stand aids or other devices operated by healthcare professionals. Its purpose is to help determine whether transfers are carried out in a way that is comfortable, dignified and safe for the older adult, and not only whether the device performs well. In clinical practice, it could guide staff training, transfer audits and equipment selection by managers and clinical teams. In research, it could serve as a basis for developing and testing tools that assess the transfer experience from the perspective of the person being transferred, alongside that of staff.

## Aim

The overall aim of this study was to develop a relational framework for evaluating comfort, dignity and safety during technology-assisted transfers involving older adults, and to examine, with interest holders, the relevance and applicability of its domains and sub-dimensions. Specifically, the study sought to:

1. Identify the domains, sub-dimensions and observable indicators of comfort, dignity and safety during technology-assisted transfers, based on the qualitative findings of Phase 1;
2. Describe how these domains relate to one another during technology-assisted transfers, as reported by participants in Phase 1; and
3. Examine interest holders’ agreement on the relevance and applicability of the domains and sub-dimensions and gather their feedback on how the framework could be used in practice (Phase 2).

## Methods

### Study Design

This study used a sequential, exploratory, mixed-methods design (Creswell & Plano Clark, 2018) to develop a relational framework for evaluating technology-assisted transfers in older adults and to examine interest holders’ appraisal of its domains and sub-dimensions. The study was conducted in two phases: Phase 1 addressed specific objectives 1 and 2, and Phase 2 addressed specific objective 3.

#### Phase 1

Phase 1 drew on a qualitative descriptive study of how older adults and healthcare professionals understand and experience comfort, dignity and safety during technology-assisted transfers. That study is reported in full elsewhere (Todam Nguepnang et al., 2026), where its recruitment, data collection and thematic analysis procedures are described in detail. The present article summarizes these elements and reports the additional analytic steps used to move from the qualitative themes to the framework, namely identifying the domains and sub-dimensions, deriving candidate indicators, and describing the relationships among the concepts (see Data Analysis).

#### Phase 2

Phase 2 consisted of a survey of interest holders, that is, residents, family caregivers and healthcare workers involved in technology-assisted transfers. Participants rated the domains and sub-dimensions of the framework and commented on their applicability, on the intended users of the framework, on its limitations and on the conditions for its use in practice. The survey combined quantitative ratings and open-ended questions. The report was informed by recommendations for mixed-methods research and framework development studies (O’Brien et al., 2014; O’Cathain et al., 2008). In this study, the survey is an appraisal of the framework by interest holders. It is not the content validation of a measurement instrument, and construct validity, reliability and criterion validity were not examined.

### Ethics

This study was approved by both the Bruyère Health Research Ethics Board (approval REB M16-24-03) and the Research Ethics Board at the University of Ottawa (approval REB H-01-24-10068).

### PHASE 1: QUALITATIVE FRAMEWORK DEVELOPMENT

This phase included a qualitative inquiry with interviews and focus groups conducted between January and August 2025. This phase was conducted across three healthcare settings in Ottawa, Canada: Perley Health (PH; long term care), Élisabeth Bruyère Hospital (ÉBH; continuing care), and SaintVincent Hospital (SVH; complex continuing care). The full methodology and findings of Phase 1 are reported in a separate study (Todam Nguepnang et al., 2026); the elements most relevant to this report are summarized below.

#### Participants and Recruitment

Participants were selected using purposive sampling (Palinkas et al., 2015). Two groups were included. Older adults and long-term care residents were eligible if they had mobility impairments, required at least two assisted transfers per day using a transfer device, and could take part in an interview in English. Healthcare professionals were eligible if they were directly involved in transfers; they included physiotherapists, physiotherapy assistants, registered nurses, registered practical nurses, personal support workers and personal care assistants. Individuals with cognitive impairment were not included, as the study was not designed to adapt its consent process and data collection methods to this population. Family caregivers were not included in Phase 1.

At ÉBH and SVH, clinical or unit managers distributed study information to eligible staff, who contacted the research team, and the research team contacted interested patients and residents for screening. At PH, staff were approached by institutional email and residents through flyers posted in common areas. The first author screened all potential participants, obtained written informed consent and scheduled data collection.

Sampling was purposive for both groups. Data collection continued until the dataset was judged rich and diverse enough for meaningful thematic interpretation: strong recurrence of patterned meanings was observed by about the twelfth interview, and all interviews and focus groups were nevertheless analyzed (Saunders et al., 2018). The number and characteristics of Phase 1 participants are reported in the Results (Table 1).

**Table 1.** Characteristics of Phase 1 participants (data from Todam Nguepnang et al., 2026)

| **Characteristic** | **Older adults and residents (n = 15)** | **Healthcare professionals (n = 15)** |
|---|---|---|
| Data collection | 15 individual interviews (30–45 min) | 4 focus groups (SVH 2; PH 2), 45-60 min |
| Setting, n | PH 5; SVH 7; ÉBH 3 | PH 9; SVH 6 |
| Sex, n | Female 6; male 9 | Female 12; male 3 |
| Age group (years), n | 51–60: 2; 61–70: 4; 71–80: 7; over 80: 2 | 30–40: 3; 41–50: 6; 51 or older: 4; not reported: 2 |
| Role, n | — | RN/RPN 5; PSW 4; PCA 3; PT/PTA 3 |
| Main medical condition, n | Stroke 2; hip or femur fracture or arthroplasty 3; bariatric care needs 2; age-related functional decline 3; other neurological, limb-related or chronic conditions 5 | — |
| Length of stay / experience with transfers | Length of stay: median about 12 months (2 months to 5 years; n = 13) | Experience: median 10 years (1.5 to 27 years; n = 13) |

### Data Collection

The interviews and discussions explored participants’ understandings of comfort, dignity and safety, as well as the factors influencing their transfer experiences.

#### Data Analysis

Interview and focus-group transcripts were coded in NVivo software, combining deductive and inductive coding, using Braun and Clarke’s six-phase reflexive thematic analysis approach (Braun & Clarke, 2006, 2019, 2021). Initial codes were generated from participant accounts, which were iteratively refined into candidate themes. Themes were subsequently examined to identify relational pathways and interactions among comfort, dignity, and safety. Framework domains and indicators were then developed through iterative discussion among the research team. Candidate indicators were organized under the three domains and refined into seven sub-dimensions, which were translated into the Phase 2 survey (see Survey Development).

The move from the qualitative themes to the framework followed four steps. First, the codes and themes related to each concept were grouped into three domains: comfort, dignity and safety. Second, within each domain, codes describing distinct aspects of the experience were grouped into sub-dimensions, for example physical and emotional comfort. Third, for each sub-dimension, the research team translated participants’ descriptions into candidate indicators, that is, observable or reportable elements of a transfer, such as explaining each step before moving the person. Fourth, statements in which participants linked one concept to another were coded as relationships and summarized in the relational pathway diagram (Figure 1). Each step was discussed with JJ and MB.

**Figure 1.**
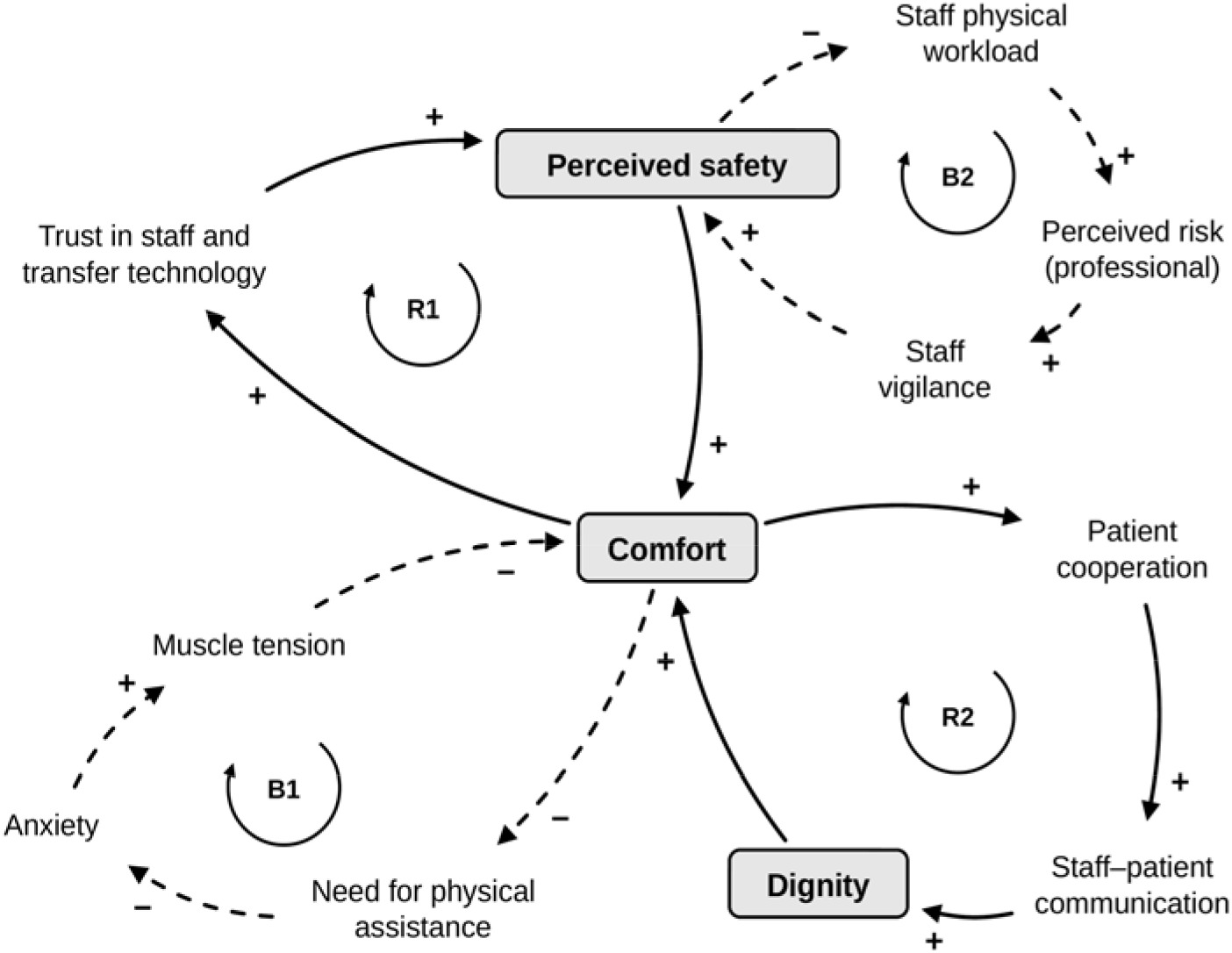
Interpretive relational pathway diagram illustrating participant-described relationships among comfort, dignity, and safety during technology-assisted transfers.

The qualitative analysis was conducted by the first author, a physiotherapist and doctoral candidate at the Interdisciplinary School of Health Sciences specializing in gerontechnology. Coding tables were shared for comment with two co-authors: JJ, a clinical psychologist and researcher in assistive technology and gerontechnology at the Interdisciplinary School of Health Sciences, and MB, a researcher at the School of Rehabilitation Sciences and the School of Human Kinetics (Aging and Movement Laboratory). Regular analytic discussions with them supported analytic rigor, reflexive interpretation and framework development (Braun & Clarke, 2021).

To illustrate the relationships among comfort, dignity, and safety described by participants, the research team drew a relational pathway diagram (Figure 1) summarizing the pathways identified in the thematic analysis. The diagram borrows the polarity signs and the reinforcing and balancing loop notation of causal loop diagrams (Sterman, 2000), but it is an interpretive illustration of the qualitative findings: it was not constructed using formal system dynamics procedures, its variables were not reviewed with participants, and it was not used to model system behaviour. In the diagram, an arrow indicates that participants described one element as influencing another. A plus sign indicates that both elements change in the same direction, and a minus sign that they change in opposite directions. A reinforcing loop (R) describes a cycle in which an initial change is amplified, whereas a balancing loop (B) describes a cycle in which it is counteracted.

### PHASE 2: SURVEY OF INTEREST HOLDERS

#### Participants and Recruitment

A purposive sample was sought in order to include variation in roles and perspectives rather than statistical representativeness, consistent with the exploratory aim of this phase. Three groups were eligible: residents who regularly experienced technology-assisted transfers; family caregivers of such residents; and healthcare workers (personal support workers, physiotherapists, physiotherapy assistants and nurses) who performed at least two transfers per day. Healthcare workers were reached through email invitations distributed by unit managers and the communications department. Residents and family caregivers were reached through flyers posted in clinical areas and weekly announcements in the Perley Health newsletter, which were also seen by staff. Interested individuals contacted the first author directly and were screened for eligibility, and participants could recommend other eligible individuals. The number of participants was determined by recruitment feasibility and by the aim of including each type of interest holder.

#### Survey Development

The domains, sub-dimensions and indicators developed in Phase 1 were translated into a structured questionnaire in English and French. For each domain, the questionnaire presented its sub-dimensions, each described by the corresponding indicators. Participants rated to what extent each sub-dimension was essential to include in the framework, which served as the measure of relevance, on a 9-point scale (1–3, not essential; 4–6, moderately essential; 7–9, absolutely essential). They could add a comment to each item. The questionnaire also asked participants to rate, on the same scale, five cross-cutting principles (for example, the inclusion of older adults with cognitive impairment) and 12 candidate indicators, in terms of their validity, relevance and usability in a real clinical setting. These ratings are reported in Supplementary File 2. Five open-ended questions asked about missing dimensions, sub-dimensions or indicators; indicators that would be difficult to operationalize in clinical practice; the primary audience for the framework; tensions or contradictions between its dimensions; and any additional comments or recommendations. The questionnaire was piloted with three members of the research team (NT, JJ,MB); minor adjustments were made, and pilot responses were not included in the final dataset. It was sent to participants by email as a Word document, which they completed and returned by email between 15 June and 31 July 2026. The complete questionnaire is provided as Supplementary File 1. It was initially designed as the first round of a Delphi process, with a second round planned for items that did not meet the agreement criteria. Because of time constraints, the study was instead conducted as a single-round survey appraising the relevance of the framework’s components.

#### Qualitative Component

Participants were invited to provide narrative comments regarding missing dimensions, sub-dimensions or indicators, indicators that would be difficult to operationalize in practice, intended users of the framework, tensions among comfort, dignity, and safety, and recommendations for future framework development and implementation.

The qualitative component was designed not only to complement the quantitative ratings but also to enrich the framework beyond the predefined indicators. Open-ended questions allowed participants to articulate concerns, contextual nuances, implementation challenges, and perspectives that could not be fully captured through Likert-scale ratings alone. Specifically, the analysis explored contextual factors, interest-holder recommendations, perceived limitations, and potential tensions among comfort, dignity, and safety. Particular attention was paid to identifying conditions under which these dimensions might be supported, constrained, or placed in tension during technology-assisted transfers.

Findings from this component were used to contextualize the quantitative appraisal results, identify factors influencing framework applicability, and highlight priorities for future implementation, evaluation, and research.

#### Data Analysis

Quantitative and qualitative data collected during Phase 2 were analyzed separately and subsequently integrated during interpretation (Fetters et al., 2013). Quantitative ratings were analyzed descriptively using medians and interquartile ranges (IQRs). Agreement criteria were specified before data analysis. Because there is no universally accepted threshold for agreement in single-round appraisal surveys, they were adapted from thresholds commonly used in Delphi and modified Delphi studies (Boulkedid et al., 2011; Diamond et al., 2014). Ratings of 7 to 9 on the 9-point scale were interpreted as agreement, adapted from the RAND/UCLA Appropriateness Method (Fitch et al., 2001). Indicators with a median rating of at least 7 and an IQR of 2 or less (median ≥7 and IQR ≤2) were considered to have achieved interest-holder agreement. Quartiles were calculated using the inclusive method (QUARTILE function in Microsoft Excel) Domain-level values were calculated from each participant’s mean rating across the sub-dimensions of the domain; sub-dimension values were calculated from the individual ratings. The percentage of respondents rating each sub-dimension 7 to 9 is reported descriptively and was not used to classify agreement. Because the survey comprised a single round without iterative feedback or group discussion, results are described as interest-holder agreement and endorsement rather than consensus.

Qualitative responses were analyzed using conventional content analysis (Hsieh & Shannon, 2005). Codes and categories were developed inductively from participant comments and subsequently organized into themes reflecting intended users, perceived limitations, interest-holder recommendations, and cross-cutting tensions. Both the optional comments attached to individual items (Sections A to C) and the answers to the five open-ended questions were analyzed; comments were coded by the research team, compared across participants and roles, and grouped into themes that extended the four areas above. Quotations are shortened to remove names, units and clinical events, and are labelled with the participant codes of Table 3. Integration of quantitative and qualitative findings occurred during interpretation, allowing interest-holder ratings to be examined alongside contextual feedback regarding framework applicability and implementation.

## Results

The results are presented according to the two phases of the study. Phase 1 reports the qualitative findings that informed the development of the preliminary relational framework. This included identifying key dimensions, indicators and interrelationships among comfort, dignity and safety. Phase 2 presents the interest-holder appraisal findings, including quantitative ratings of framework indicators, as well as qualitative feedback on the applicability of the framework, the challenges of its implementation, and future directions. Together, these findings informed the development of the final, interest-holder-endorsed framework.

Appraisal findings should be interpreted cautiously because resident and caregiver perspectives comprised a relatively small proportion of respondents.

### Phase 1. Framework Development

a total of Phase 1 comprised 15 semi-structured interviews with older adults and residents and four focus groups with a total of 15 healthcare professionals (Table 1). No minimum age was set. Participants were eligible if they had mobility impairments and required at least two technology-assisted transfers per day. Most were aged 61 or over, and two were aged 51–60. Of the 31 people approached across both groups, one declined and 30 took part. No family caregivers were included in Phase 1, and individuals with cognitive impairment were not included (see Methods). The full Phase 1 findings are reported in Todam Nguepnang et al. (2026).

### Participants’ Understanding of Comfort, Dignity and Safety

Participants consistently described comfort, dignity, and safety as interconnected dimensions of transfer experiences. Rather than being experienced independently, these concepts emerged through interactions among older adults, healthcare providers, transfer technologies, and organizational conditions.

Comfort extended beyond physical sensations and included emotional reassurance, predictability, confidence, and the ability to feel relaxed throughout the transfer process. Dignity was associated with respect, privacy, autonomy, communication quality, and recognition of personal preferences. Safety encompassed both physical protection from injury and emotional security, including trust in caregivers and transfer technologies. Residents and professionals agreed on the meaning of the three concepts but described different mechanisms (Todam Nguepnang et al., 2026). Both groups linked comfort to the absence of pain. Residents, however, attributed discomfort mainly to the fit and reliability of the equipment, such as slings that shear the skin or batteries that run out during the transfer. Professionals emphasized the conditions of the transfer, in particular explaining each step and reading non-verbal cues: “letting them know, step by step, what you’re doing” (S15). Both groups also linked dignity to respect and privacy. Residents stressed that the device itself confers no dignity, and that dignity is restored or withheld by staff attitude: “There is no dignity in being moved via a lift. However, I feel dignified by the attitude of the staff” (P02). Professionals described concrete practices, such as closing doors and curtains and respecting cultural preferences for same-gender care. For safety, residents relied on trust in a known and competent operator, and described transfers by float staff as “an awful experience” (P02). Professionals described safety as clinical judgment, that is, adapting the transfer to the resident’s fluctuating condition, within constraints such as waiting for a second staff member. Decisional autonomy appeared mainly in residents’ accounts, as a need to remain in control. Some residents even directed inexperienced staff themselves (P01).

Illustrative participant quotations for each domain are presented in Table 2.

**Table 2.** Illustrative Phase 1 participant quotations by domain (P = older adult or resident; S = staff/healthcare professional)

| **Domain** | **Illustrative participant quotation (Phase 1)** | **Participant** |
|---|---|---|
| Comfort | “They like to be talked to before being moved. It makes them feel respected and less anxious.” | Healthcare professional, RPN (S01) |
|  | “When there’s no pain involved [...] I feel comfortable when getting moved. No pain or anything.” | Older adult or resident (P05) |
|  | “Not having any physical discomfort and not being in poor positioning that would make you feel awkward...” | Healthcare professional, RPN (S09) |
| Dignity | “There is no dignity in being lifted naked in the sling! [...] everything is always just out there, exposed to the world.” | Older adult or resident (P02) |
|  | “Kind, considerate, and they understand what you’re going through, that is feeling treated with dignity.” | Older adult or resident (P06) |
|  | “Preserving their sense of self [...] making sure that they feel respected as a person.” | Healthcare professional, RPN (S09) |
| Safety | “The effectiveness of the staff is 100% related to how safe I feel.” | Older adult or resident (P02) |
|  | “Falling! You can feel unsafe if you think you are going to fall.” | Older adult or resident (P12) |
|  | “Safety equals the right equipment for the right patient for the right reasons, causing no harm.” | Healthcare professional, RN (S15) |

Importantly, participants rarely discussed these dimensions in isolation. Instead, they described transfer quality as emerging from the interaction of multiple physical, emotional, relational, and organizational factors.
Together, these dimensions contributed to participants’ perceptions of transfer quality.

**Table 3.**
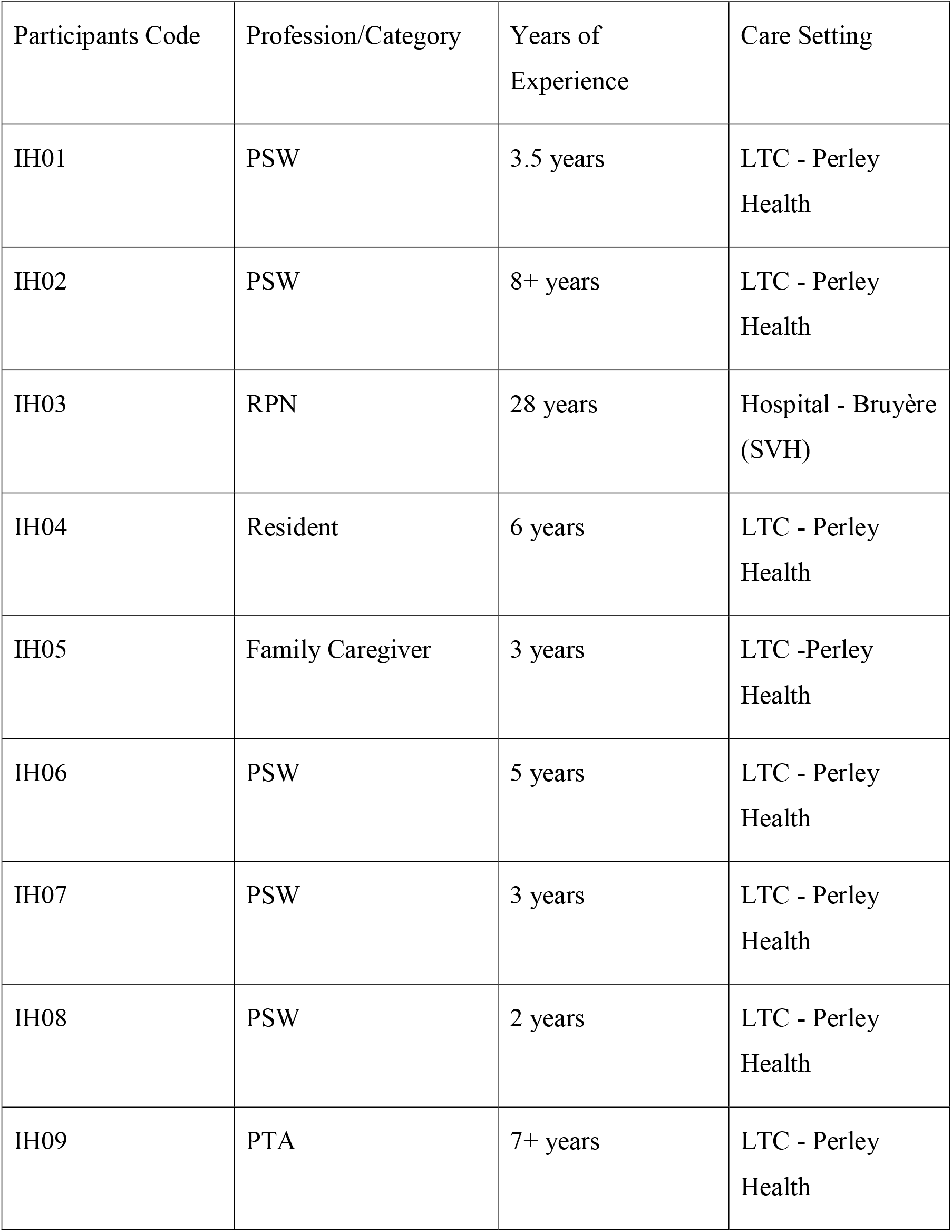
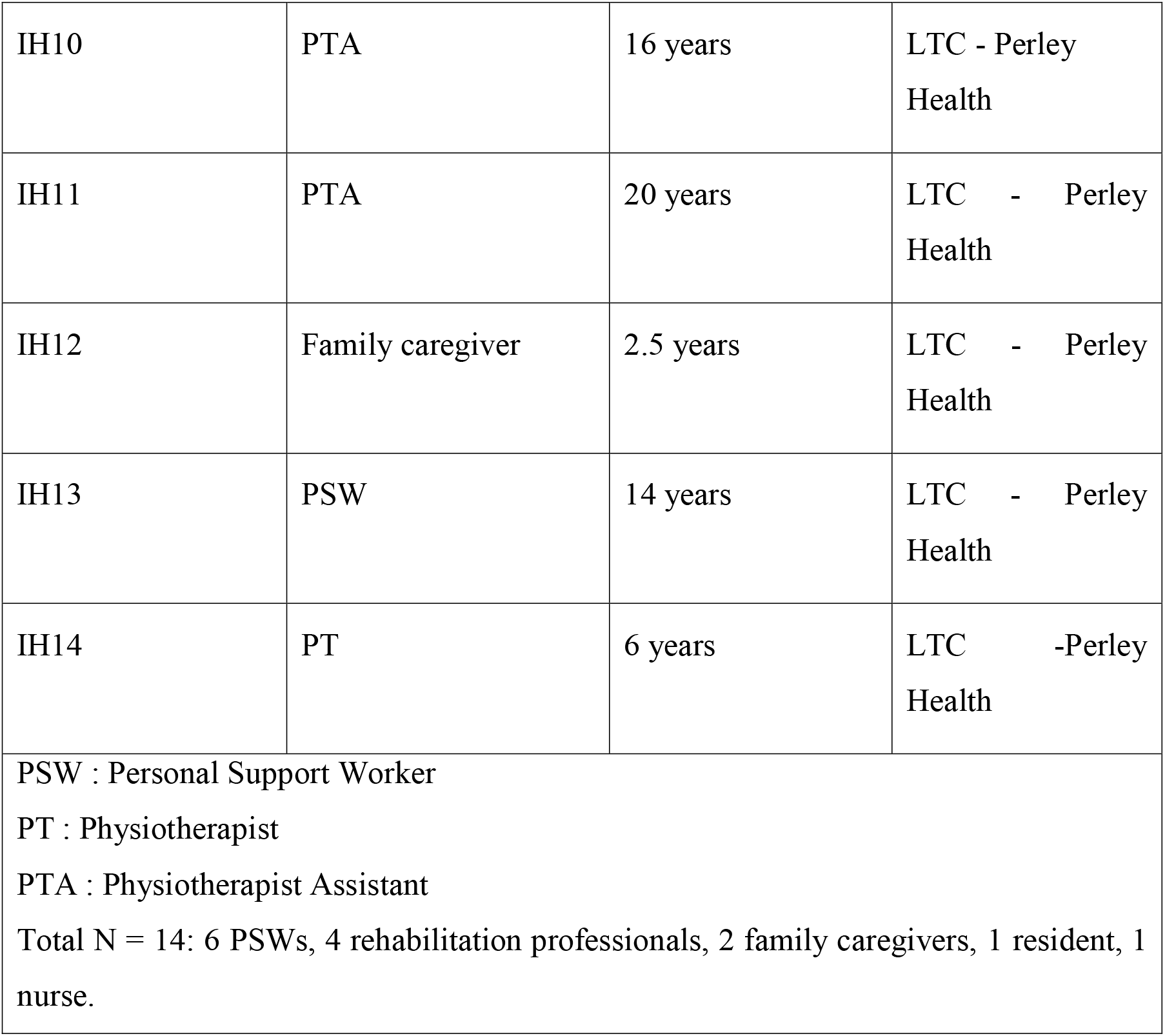
Phase 2 participant characteristics (IH = interest holder)

| Participants Code | Profession/Category | Years of Experience | Care Setting |
|---|---|---|---|
| IH01 | PSW | 3.5 years | LTC - Perley Health |
| IH02 | PSW | 8+ years | LTC - Perley Health |
| IH03 | RPN | 28 years | Hospital - Bruyère (SVH) |
| IH04 | Resident | 6 years | LTC - Perley Health |
| IH05 | Family Caregiver | 3 years | LTC -Perley Health |
| IH06 | PSW | 5 years | LTC - Perley Health |
| IH07 | PSW | 3 years | LTC - Perley Health |
| IH08 | PSW | 2 years | LTC - Perley Health |
| IH09 | PTA | 7+ years | LTC - Perley Health |
| IH10 | PTA | 16 years | LTC - Perley Health |
| IH11 | PTA | 20 years | LTC - Perley Health |
| IH12 | Family caregiver | 2.5 years | LTC - Perley Health |
| IH13 | PSW | 14 years | LTC - Perley Health |
| IH14 | PT | 6 years | LTC -Perley Health |

PSW : Personal Support Worker
PT : Physiotherapist
PTA : Physiotherapist Assistant
Total N = 14: 6 PSWs, 4 rehabilitation professionals, 2 family caregivers, 1 resident, 1 nurse.

### Interconnections among Comfort, Dignity and Safety

Participants described multiple dynamic relationships linking the three dimensions. Communication fostered trust. Trust reduced anxiety. Reduced anxiety improved comfort and cooperation. Improved cooperation increased perceived safety. Increased safety reinforced dignity by reducing feelings of vulnerability and loss of control. These relationships suggest that comfort, dignity, and safety function as interconnected components of a broader relational transfer experience. Together, these relationships positioned comfort and perceived safety as structural hubs within the lived experience of transfers, with dignity acting as a relational bridge linking communication, autonomy, and emotional reassurance.

Figure 1 presents a relational pathway diagram drawn by the research team to illustrate these pathways (see Methods). The diagram uses selected causal-loop notation conventions to visualize thematic relationships identified in the qualitative analysis. It is intended as a conceptual representation rather than a formal systems-dynamics model, and the pathways and feedback loops should be interpreted as hypotheses for future empirical investigation.

Arrows show influences identified in the qualitative data; + = change in the same direction, − = change in the opposite direction; R = reinforcing loop (solid arrows); B = balancing loop (dashed arrows); shaded boxes = the three core constructs.

The diagram illustrates two reinforcing loops, which represent self-sustaining relational cycles: trust in the staff and the transfer technology increases perceived safety, which increases comfort, which in turn reinforces trust (R1); and staff-patient communication supports dignity, which increases comfort and patient cooperation, which further supports communication (R2). Two balancing loops represent self-correcting dynamics: patient anxiety increases muscle tension, reducing comfort and increasing the need for physical assistance, which in turn reduces anxiety (B1); and staff physical workload increases perceived risk and vigilance, improving perceived safety and subsequently reducing workload (B2). Participants’ accounts illustrate these loops. For R1, one resident linked trust to comfort: “I feel comfortable because I know what they’re doing […] I trust them” (P15). For R2, another resident described the staff behaviours through which dignity is preserved: “How are you treating the person? Are you maintaining eye contact? Are you stopping to check in?” (P06). For B2, professionals described adjusting the transfer method when residents were weaker: “You have to use your clinical judgment” (S09). Loop B1 reflects the research team’s interpretation of the qualitative data rather than a relationship described explicitly by participants.

### Preliminary Indicator Framework

Based on the relational structure described above, thematic analysis of the interviews and focus group discussions was conducted. The analysis helped to identify a pool of candidate indicators organized under three core dimensions: comfort, dignity, and safety. Comfort was described as physical and emotional, with physical comfort including pain reduction, positioning, and bodily stability; and emotional comfort encompassing reassurance, clarity of explanations, and pacing. Dignity encompassed privacy, bodily intimacy, decisional autonomy, and respectful, culturally sensitive communication. Safety included physical safety (equipment reliability, technical competence) and emotional safety (trust and perceived security). The conceptual structure of these indicators is represented as overlapping sets rather than independent checklists. Their shared core autonomy, inclusion, and respect reflects participants’ descriptions of person-centered transfers (Figure 2).

**Figure 2.**
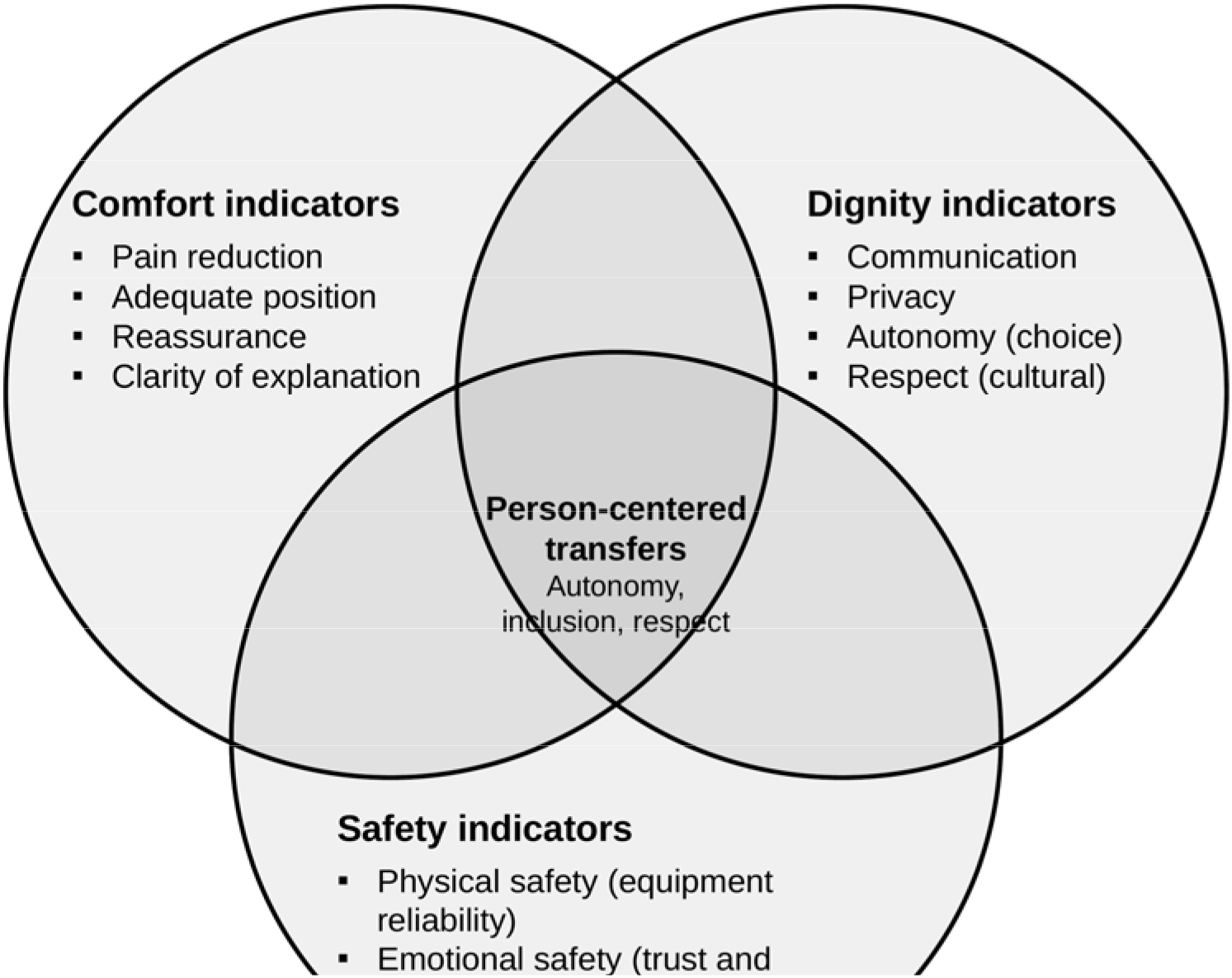
Comfort, dignity, and safety indicators identified from the qualitative data set, and their shared core: person-centered transfers.

### Summary of Phase 1 Findings

Phase 1 findings resulted in the development of a preliminary relational framework organized around three interrelated domains: comfort, dignity, and safety. The qualitative analysis also identified seven sub-dimensions (physical comfort, emotional comfort, privacy and intimacy, decisional autonomy, communication quality, physical safety and emotional safety), each described by observable indicators (Tables 4 and 9), and highlighted multiple relational pathways connecting these domains. Together, these findings provided the conceptual foundation for interest-holder appraisal in Phase 2.

**Table 4.** Quantitative agreement on the framework indicators.

| **Dimension / sub-dimension** | **Median** | **IQR** | **Agreement level** | **Key finding** |
|---|---|---|---|---|
| A1. Comfort | 9.0 | 1.0 | Strong agreement | Pain management is vital to prevent “responsive behaviors.” |
| A1a. Physical comfort | 9.0 | 0.8 | Strong agreement | Pain reduction is a top priority for all. |
| A1b. Emotional comfort | 9.0 | 1.0 | Strong agreement | Essential for person-centered care. |
| A2. Dignity | 8.3 | 1.3 | High agreement | High value on respect, though clinical reality poses challenges. |
| A2a. Privacy & intimacy | 9.0 | 2.0 | High agreement | Often compromised during clinical tasks such as showering. |
| A2b. Decisional autonomy | 8.5 | 2.0 | High agreement | Challenging to implement for residents with advanced dementia. |
| A2c. Communication quality | 9.0 | 1.8 | High agreement | Respectful language is highly valued. |
| A3. Safety | 9.0 | 0.5 | Strong agreement | Viewed as the foundational, “no-brainer” dimension. |
| A3a. Physical safety | 9.0 | 0.0 | Perfect agreement | Described as the base of Maslow's hierarchy. |
| A3b. Emotional safety | 9.0 | 1.0 | Strong agreement | Crucial for building trust in equipment. |

**Note.** n = 14. Sub-dimension values are medians and IQRs of the 14 individual ratings (inclusive quartile method). Domain values are the median and IQR of each participant’s mean rating across the domain’s sub-dimensions. Agreement level: perfect = IQR 0; strong = IQR above 0 to 1; high = IQR above 1 to 2. All rows met the criteria of median ≥ 7 and IQR ≤ 2.

### Phase 2. Survey of Interest Holders

#### Participant Characteristics

Fourteen interest holders completed the survey, representing the key roles involved in technology-assisted transfers: personal support workers, rehabilitation professionals, family caregivers, a registered practical nurse, and a resident. Thirteen participants were affiliated with long-term care, and one with a hospital setting. Experience with transfer technologies ranged from two to more than twenty years. This composition ensured representation across frontline staff, residents, and informal caregivers (Table 3).

Although healthcare professionals represented the majority of participants, the inclusion of residents and family caregivers ensured that the appraisal process incorporated experiential perspectives alongside clinical expertise.

##### Ratings of the Framework Domains and Sub-dimensions

Comfort received strong interest-holder support, with the domain achieving a median rating of 9.0 (IQR = 1.0). Physical comfort achieved strong agreement among participants (median = 9.0; IQR = 0.8), while emotional comfort also demonstrated high levels of agreement (median = 9.0; IQR = 1.0).

Dignity reached overall interest-holder agreement (median = 8.3; IQR = 1.3), although greater variability was observed across its sub-dimensions. Privacy and intimacy received a median rating of 9.0 (IQR = 2.0), decisional autonomy a median rating of 8.5 (IQR = 2.0), and communication quality a median rating of 9.0 (IQR = 1.8).

Safety demonstrated the strongest interest-holder agreement among the three domains (median = 9.0; IQR = 0.5). Physical safety achieved perfect agreement (median = 9.0; IQR = 0.0), while emotional safety also received strong support (median = 9.0; IQR = 1.0).

Overall, all domains and sub-dimensions met the predefined criteria for interest-holder endorsement. Figure 3 shows the distribution of the individual ratings. The proportion of participants rating each sub-dimension 7 to 9 ranged from 78.6% (decisional autonomy) to 100% (physical comfort and physical safety). However, variability was more pronounced among dignity-related indicators than among comfort and safety indicators. Detailed quantitative results are presented in Table 4.

**Figure 3.**
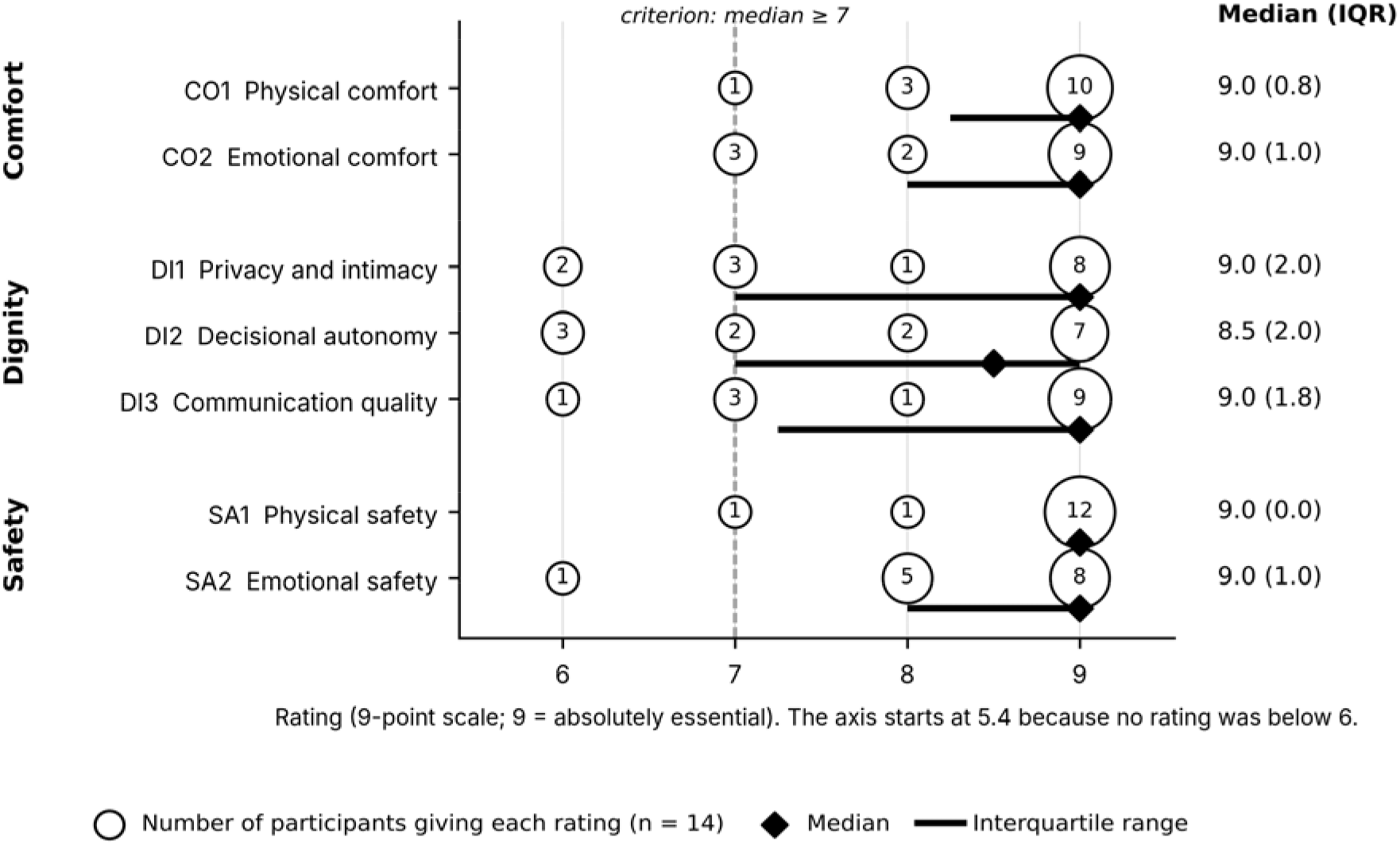
Distribution of interest-holder ratings of the seven sub-dimensions (n = 14). Circles show the number of participants who gave each rating; diamonds show the median and horizontal bars the interquartile range. The dashed line marks the agreement criterion (median ≥ 7).

The cross-cutting principles and candidate indicators received more varied ratings (Supplementary File 2). Four of the five cross-cutting principles met the agreement criteria. Systematic documentation of individual preferences before each transfer did not (median 7.0; IQR 3.0). Nine of the 12 candidate indicators met the criteria. The three that did not were the caregiver maintaining eye contact throughout the transfer (median 5.0; IQR 2.0), post-transfer feedback (median 8.0; IQR 3.0) and cumulative comfort assessed at 1, 4 and 12 weeks of device use (median 7.0; IQR 2.25). These items concern what can realistically be done during or after each transfer, which echoes participants’ comments on time and documentation.

Illustrative comments from the survey are given below for each domain (participant codes as in Table 3).

###### Comfort

A Personal Support Worker (PSW) wrote that ’minimizing pain and discomfort is essential to maintaining the dignity of the resident/patient’ (IH01). A family caregiver described how, when lifting a very thin and frail person, the chest strap of a sling “digs in under the armpits”.

###### Dignity

Privacy was considered achievable in practice: ’Efforts can be made, such as covering with towels, to maintain dignity’ (IH01). A resident wrote that ’ensuring the resident understands what is happening and why is paramount’ (IH04).

###### Safety

A PSW explained that, if someone is not safe, then communication and other things lack importance (IH01). A family caregiver linked emotional safety to continuity of staff, explaining that when the assigned person is not someone the resident is used to, their sense of control and trust in the caregiver and the equipment may suffer (IH05).

While interest-holder endorsement was observed across all domains and indicators, the open-ended responses provided important contextual information regarding their applicability in practice. Participants elaborated on implementation challenges, contextual constraints, intended users of the framework, and tensions affecting the operationalization of comfort, dignity, and safety in real-world transfer settings. These qualitative findings are presented below.

### Qualitative Feedback on Framework Applicability

Analysis of the open-ended responses revealed four key areas (a fifth section reports additional comments) relevant to the applicability and implementation of the framework: intended users, perceived limitations, interest-holder recommendations and cross-cutting tensions. These findings complemented the quantitative appraisal results by providing contextual information on how the framework could be used in practice.

#### Intended Audience

Twelve participants responded to the item identifying the primary intended audience for the framework. Clinicians and frontline staff (8 of 12 respondents) and managers and organizational leaders (7 of 12) were most frequently named, followed by researchers (3), policymakers (3), and residents and families (2), and three respondents answered “everyone” (Table 5). These results underscore the need for both organizational and frontline engagement to support ethical transfer practices.

**Table 5.** Intended audience for the framework.

| **Audience category** | **Respondents naming the group, n=12 (%)** | **Primary role and rationale** |
|---|---|---|
| Managers and organizational leaders | 7/12 (58%) | Responsible for resource allocation, staffing decisions, and policy creation; meaningful improvement depends on their commitment. |
| Clinicians and frontline staff | 8/12 (67%) | PSWs, PTAs, and RPNs performing daily transfers; use the framework to guide daily clinical practice. |
| Researchers | 3/12 (25%) | Secondary audience using clinical details to generate outcome statistics and further validate the framework. |
| Policymakers and ministries | 3/12 (25%) | Responsible for systemic changes such as improved staff-to-resident ratios and long-term care regulation. |
| Residents and families | 2/12 (17%) | Directly involved population who should understand the framework's rationale; residents should provide primary input. |

#### Perceived Limitations

Participants identified six key recurring categories of limitations of the framework as presented in the survey (Table 6). These limitations may correspond to the balancing loops illustrated in Figure 1, which depict how contextual constraints can counteract ideal relational dynamics.

**Table 6.** Perceived limitations of the proposed framework.

| **Limitation category** | **Key issues** |
|---|---|
| Documentation burden | Transfers were described as “a GO Go GO process”; documenting every transfer was seen as redundant and unrealistic given time constraints (IH01, IH06, IH12, IH13). |
| Severe cognitive impairment | The framework relies on informed consent, which is problematic for residents with advanced dementia; one family caregiver wrote that each technological transfer “causes a new trauma” (IH12). |
| Choice vs. safety tension | A major contradiction exists between a resident's personal preference and their physical safety, sometimes forcing staff to override autonomy. |
| Systemic and environmental barriers | The framework does not fully account for short staffing or poor communication across shift changes. |
| Equipment and maintenance | The framework assumes equipment is always ready, overlooking issues such as uncharged batteries or improperly fitted slings, which can cause skin tears or pain. |
| Scope and terminology | One resident described the move between hospital and long-term care, including return arrangements and payment (IH04). This may reflect a reading of “transfer” as a change of setting; the term should be defined in the instrument. |

### Recommendations by Participant Category

The recommendations varied according to the interest-holder group (see Table 7). When asked what would be needed to apply the framework in practice, healthcare professionals emphasized the importance of management leadership, adequate staffing, competency-based training, conflict resolution skills and updated lift models. Two family caregivers recommended dementia-specific transfer protocols, prioritization of human-to-human transfers (rather than using technology) for advanced Alzheimer’s disease, automatic involvement of substitute decision-makers, and financial redress for damaged clothing.

**Table 7.** Recommendations by participant category.

| **Participant group** | **Primary recommendations** |
|---|---|
| Healthcare professionals (n=11) | Stronger management leadership, fair workloads, and adequate staffing; competency-based testing (not only passive training); conflict-resolution training; and prioritizing newer lift models. |
| Residents (n=1) | Protocols for hospital-to-long-term-care transitions so residents do not have to advocate for themselves while ill; residents should be the primary source of input for framework appraisal. |
| Family caregivers (n=2) | Dementia-specific transfer protocols and prioritization of human-to-human transfers for residents with advanced Alzheimer's disease; automatic involvement/notification of substitute decision-makers; and financial redress for damaged clothing. |

### Cross-Cutting Tensions

Four cross-cutting tensions emerged from qualitative analysis (Table 8):

1. Documentation burden vs. clinical reality
2. Cognitive impairment gap
3. Autonomy vs. safety divergence
4. Systemic accountability

**Table 8.** Cross-cutting tensions.

| **Theme** | **Analysis and key insights** |
|---|---|
| Documentation burden | Perceptions of documentation were mixed. Several healthcare professionals and one family caregiver said that documenting every transfer would be unrealistic due to staffing and time constraints (IH01, IH06, IH12 and IH13). Two clinicians suggested only documenting when there is a change (IH03 and IH09). Meanwhile, the resident and another family caregiver requested that preferences and decisions be recorded and shared with substitute decision-makers (IH04, IH05). |
| Cognitive impairment gap | The framework assumes a cognitively intact resident. Participants from various roles suggested that residents with advanced dementia require different considerations (IH01, IH02, IH12 and IH13). One family caregiver described technology-assisted transfers as traumatic, saying that each one caused “a new trauma” (IH12). |
| Autonomy vs. safety | Participants disagreed more about who should decide than about whether choice matters. One resident wrote that the final decision rests with them or their caregiver (IH04), while a family caregiver said they wanted to be informed of every decision (IH05). In contrast, healthcare professionals said they had to intervene when a choice would harm the resident or others (IH11, IH13). Family caregivers also favoured caution: “Always err on the side of caution for safety” (IH05), and 'transfers should be what is best for the patient, not just what is easier for the staff' (IH12). |
| Systemic accountability | Frontline staff alone cannot uphold ethics; success requires management commitment to resource allocation and policy change. |

**Table 9.**
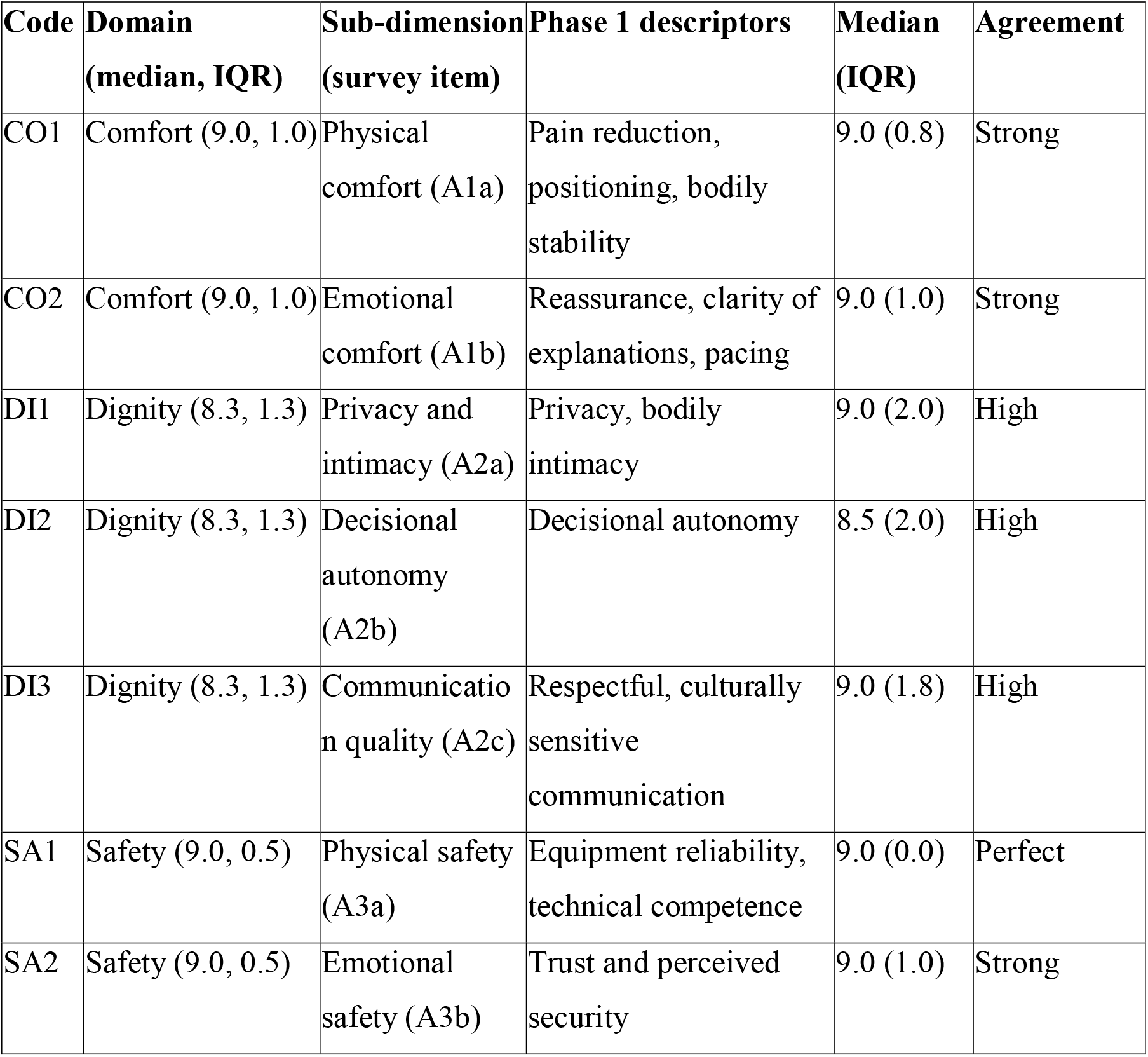
Interest-holder-endorsed framework: domains, sub-dimensions and indicators.

These tensions illuminate why certain dignity-related indicators showed greater variability and highlight structural constraints that shape transfer practice.

### Additional Comments on the Framework and Indicators

All 14 participants provided written feedback, either on specific items (155 comments from 12 participants) or in response to open questions (47 responses from 12 participants). Content analysis identified eight themes that build on the above findings. Quotations have been shortened and anonymized.

#### Staffing and time as preconditions

Eight participants (IH01, IH05, IH06, IH07, IH10, IH12, IH13 and IH14) described these as the conditions that determine whether the framework’s standards can be met. One PSW wrote that “having only two PSWs and one float staff member on a behavioural unit is often insufficient to safely meet residents’ complex needs while maintaining quality care” (IH07), while another described transfers as “a GO GO GO process” (IH13). Staff working casual or extra shifts reportedly had little time to read each resident’s care plan (IH13), and were not always informed of events that occurred in their absence (IH05).

#### Documentation is valued in principle but limited in practice

Ten participants commented on documentation, and views were mixed. Some considered it essential for accountability, for instance when there is a discrepancy between what was said and what was actually completed (IH09). Others wanted preferences and decisions to be recorded, and for substitute decision-makers to receive copies (IH04, IH05). Others considered documentation before every transfer to be unrealistic given the workload (IH01, IH06, IH12 and IH13). Two participants proposed documentation triggered by a change. The RPN wrote that it ’is usually required only if there are changes, meaningful or extended, relevant to the safety and appropriate function of the transfer’ (IH03), while a PTA asked, ’Unless there is a change in status, why would the preference change each time a transfer is required?’ (IH09). The physiotherapist added that, while the information exists, it rarely records whether the person’s preferences were considered (IH14).

#### Equipment: readiness, fit and design

In addition to availability (see Table 6), participants described how device design can affect comfort and dignity. Examples included a chest strap that “digs in under the armpits” of a thin, frail person (IH12), slings that do not cover the whole back, leaving clothing displaced and the back exposed (IH05), and a lift that was not locked or whose battery needed charging at the time of use (IH05). Opinions on routine checks diverged. One PSW considered signing a check before every transfer ’redundant’ (IH01), while another thought it unnecessary where lifts are used constantly and regularly serviced (IH02). Others, however, saw checking before each use as part of safety protocol and as something to include in the care plan (IH05, IH13). Three participants raised the issue of caregivers’ own comfort and risk of injury, noting that lifts help when used correctly (IH02, IH05 and IH09).

#### Cognitive impairment and responsive behaviours

Four participants (IH01, IH02, IH12 and IH13) stressed that advanced cognitive impairment changes the meaning of comfort, consent and communication. One family caregiver wrote that residents with Alzheimer’s “do not have the capacity to truly understand what is going on in a technological transfer” and that each transfer “causes a new trauma” (IH12). She requested “separate considerations for dementia patients” and that the potential harm of technological transfers be evaluated before they are implemented. One PSW requested that the framework include residents who cannot express their needs, and another described staff using their best judgement to make decisions on behalf of residents who cannot consent. They also noted that falls involving normally independent residents require the use of a lift, which can cause confusion (IH02). A PTA noted that residents who expect pain are “more likely to refuse the use of the device” (IH11). Indicators such as cumulative comfort at 1, 4 and 12 weeks, and post-transfer feedback, were deemed irrelevant in cases of impaired short-term memory (IH12).

#### Choice, consent and who should decide

Participants endorsed informed choice but described difficulty in applying it. The physiotherapist said that choice was the key issue: when it matched expert recommendations, it worked; otherwise, discussion "ends up being more of an imposed choice" (IH14). One PTA noted that a preferred device may be unsafe given a resident’s physical limitations (IH11), while a PSW said that staff must intervene when a choice would harm the resident or others (IH13). A family caregiver said that no transfer option was ever offered, and a resident wrote that the final decision rests with them or their caregiver, in consultation with the care team. Views on family involvement differed. A family caregiver wanted advocates and powers of attorney to be informed of every decision and to be present during transfers (IH05). In contrast, the physiotherapist identified family or substitute decision-maker expectations as a main hurdle (IH14).

#### Management, supervision and accountability

Management was raised from different positions. A PSW wrote that “stronger management support” was missing from the framework, and that managers and organizational leaders should be its primary audience (IH07). One PTA saw managers as “most involved in care” (IH10), while another saw them as enforcing “the parameters for safety”(IH09). However, a PSW countered that managers “change too often and some are not aware of what actually happens on the unit itself” (IH06). A family caregiver requested that executives “hold the management providing the service accountable for their communication, supervision and transparency” towards families and described practices that differed between units and shifts (IH05).

#### Training, competence and continuity

Participants requested that training be verified and renewed, including testing to ensure that workers have understood and remembered how to perform safe transfers (IH09), reassessments every few years (IH02), retraining in basic skills (IH13) and language and communication competence (IH05). Familiar staff were linked to trust: when the assigned person ’is not someone they are used to’, residents’ sense of control and trust in caregivers and equipment may be affected (IH05). One family caregiver called for best practices for each resident to be communicated across shifts (IH12).

#### Dignity in practice, feasibility of indicators and scope

Participants suggested concrete ways to promote dignity: covering the body and explaining each action during personal care (IH01, IH05); visible name badges and introductions at every point of contact (IH05); and carrying out personal care in bed rather than while the resident is suspended in a lift (IH05). Eye contact was valued but not considered feasible throughout a transfer because caregivers also need to watch the equipment, the landing place, and the resident (IH04, IH09, IH10, IH13). One family caregiver suggested that looking up at the caregiver could help to prevent dizziness and the fear of falling (IH05). Post-transfer feedback was considered “the only way to make improvements” (IH04), but it was also seen as uncommon and mostly negative (IH02). Participants also identified additional topics: falls and lifting from the floor, indwelling catheters and leg bags, and devices not covered by the survey, such as floor-lift slings used after falls and resident-specific wheelchairs (IH05). One resident appears to have interpreted ’transfer’ as moving between long-term care and hospital (Table 6; IH04), suggesting that the term should be defined in the instrument. Finally, one family caregiver suggested involving regulators, the Ministry of Long-Term Care, and private service providers in future work.

### Final Interest-holder-endorsed framework

Integration of the Phase 1 and Phase 2 findings resulted in a final relational framework for evaluating technology-assisted transfers in older adults. The framework retained the three domains identified during qualitative inquiry (comfort, dignity, and safety) and incorporated seven interest-holder-supported sub-dimensions. Findings from the qualitative appraisal component further highlighted contextual conditions and implementation tensions influencing framework application in real-world care settings. Only the domains and sub-dimensions were rated by participants. The relational pathways and the contextual and implementation factors shown in Figure 4 were derived from the qualitative data and open-ended comments, and were not rated.

**Figure 4.**
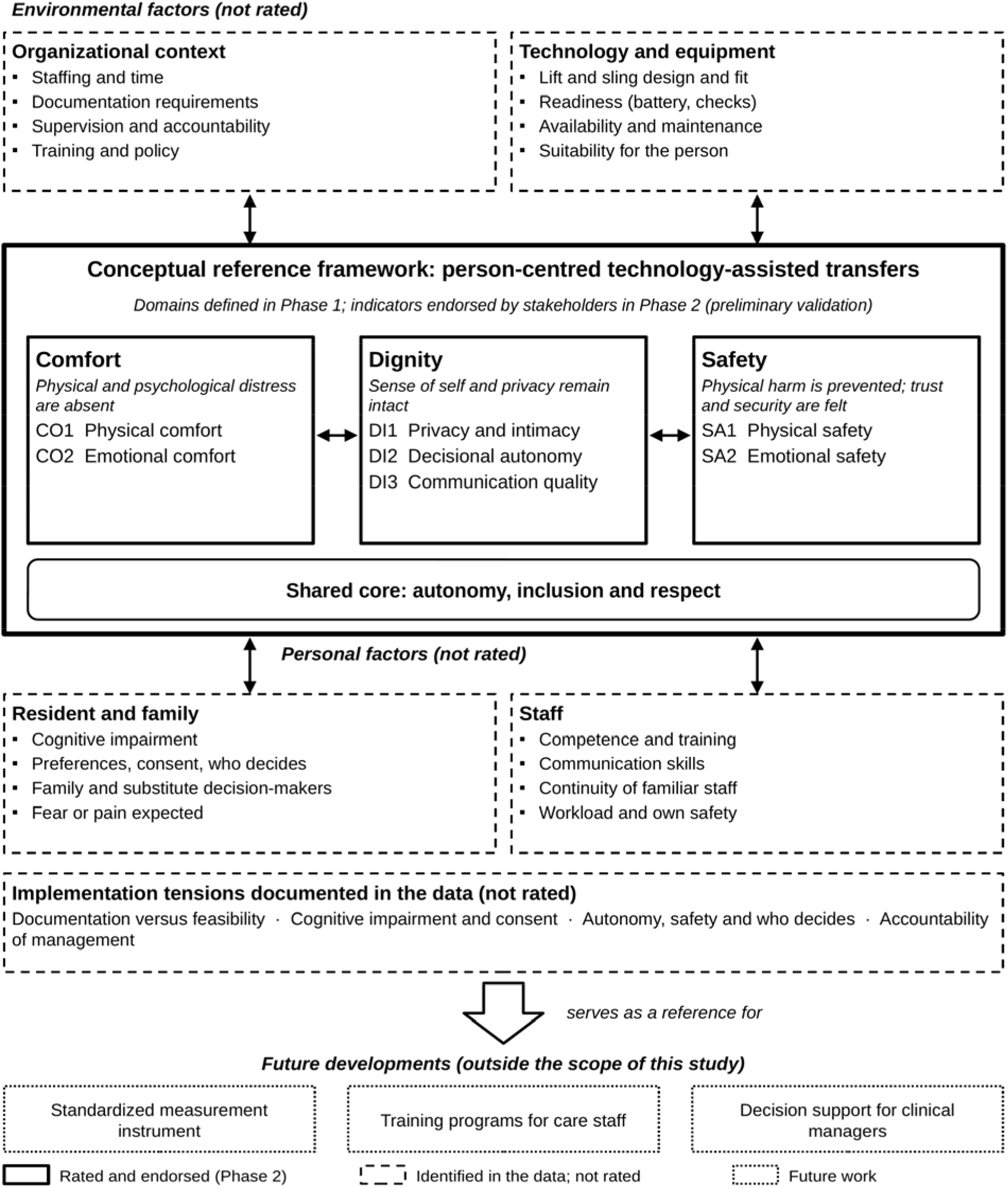
Conceptual reference framework for evaluating technology-assisted transfers.

Figure 4 presents the final interest-holder-endorsed framework. Tables 9 and 10 summarize its domains, sub-dimensions and indicators, relational pathways, and implementation factors.

**Table 10.**
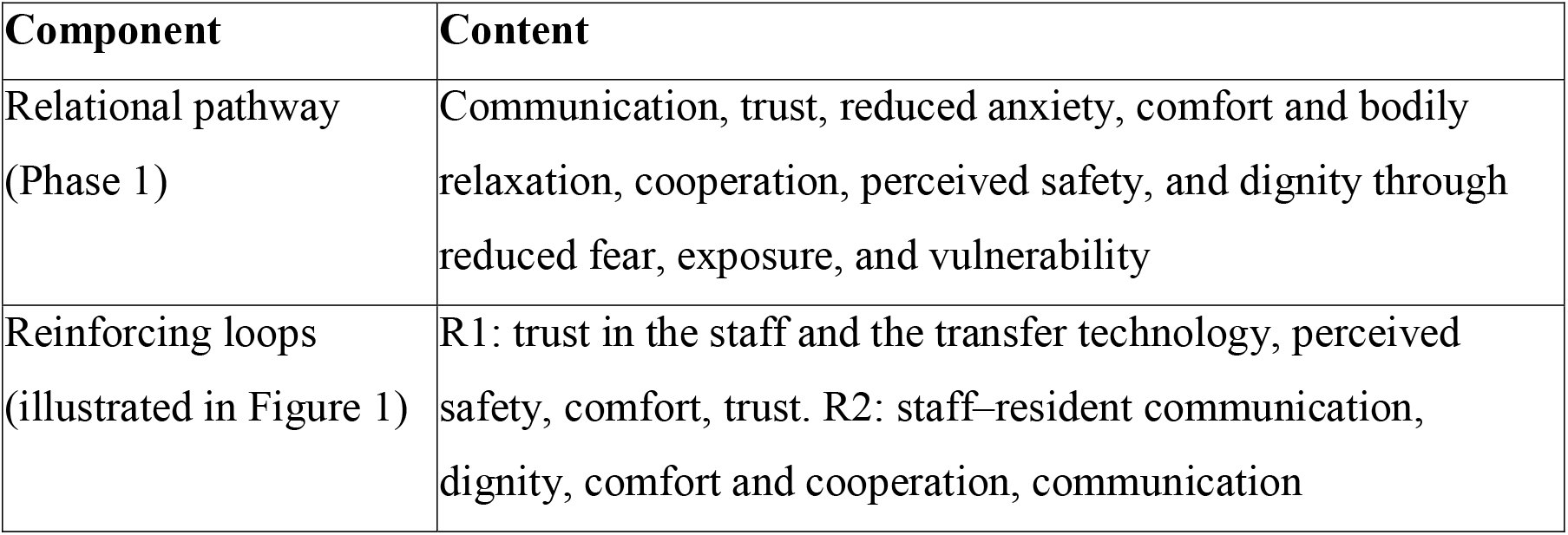
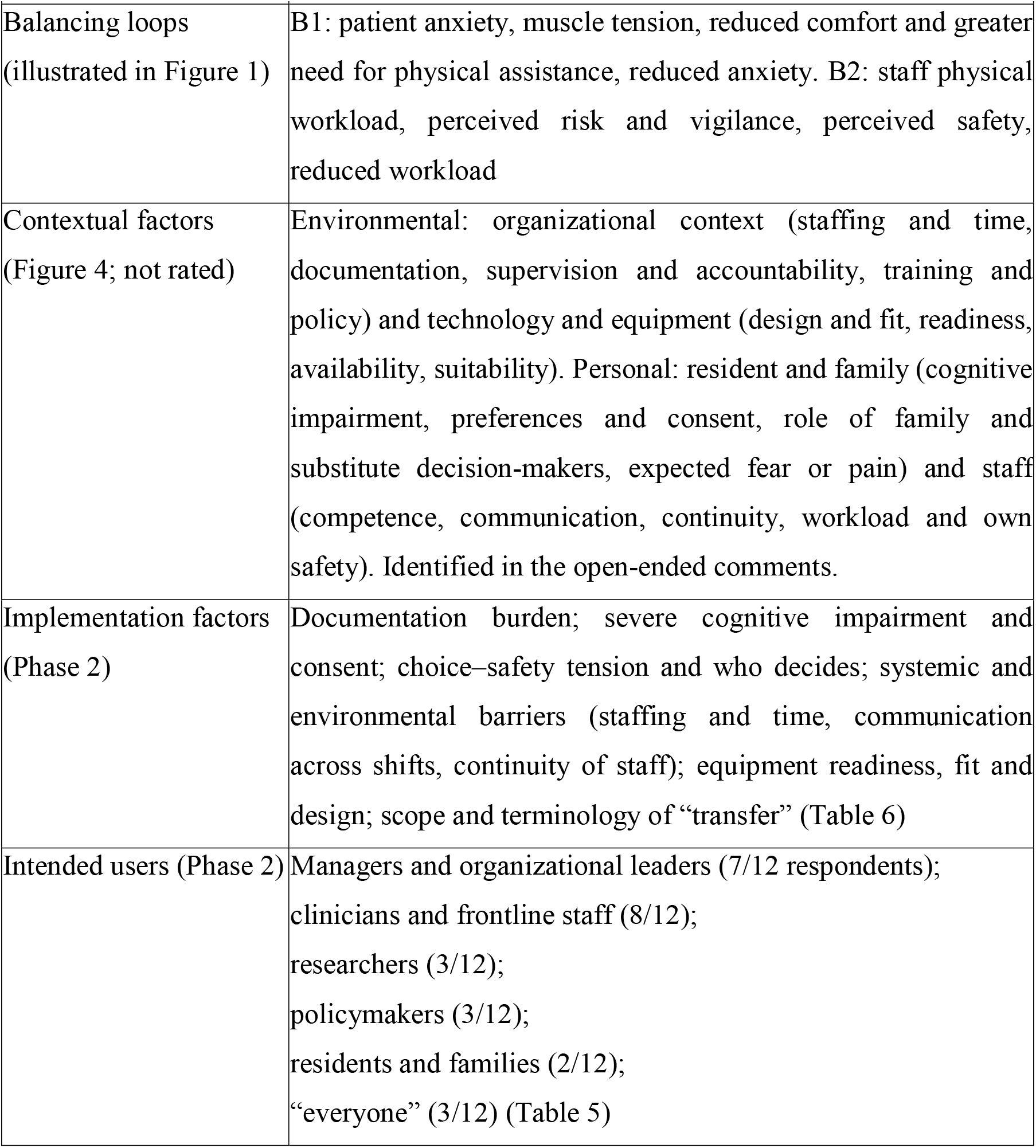
Interest-holder-endorsed framework: relational pathways and implementation factors.

## Discussion

This study’s main contribution is a relational framework for evaluating technology-assisted transfers. It conceptualizes comfort, dignity and safety as interconnected dimensions of the transfer experience rather than as isolated outcomes. It comprises three domains, seven sub-dimensions endorsed by interest holders, and the contextual conditions and tensions that shape their implementation (Tables 9 and 10). To our knowledge, no previous study had defined, with the people involved, what constitutes a good technology-assisted transfer. Before something can be measured, taught or decided upon, it must first be defined. In this respect, the framework’s logic resembles that of the International Classification of Functioning, Disability and Health (World Health Organization, 2001), from which measurement instruments, training programs and policies were later developed. The analogy has limits. Unlike the ICF, the framework has no standardized qualifiers or rating scale, was not developed through international consensus, and its contextual factors have not been rated. Its use to develop a measurement instrument, training programs or decision support for managers (Figure 4) will require further research.

### What the Framework Adds to Existing Knowledge

Traditionally, the focus of technology-assisted transfer research has been safety. Comfort has been examined less often, and dignity has largely been confined to ethical and qualitative discussions (Collis Pellatt, 2005; Jacobson, 2007; Kolcaba, 2003; Oosterveld-Vlug et al., 2014; Webster & Bryan, 2009). Similarly, evaluations of transfer technologies have focused on technical performance, injury prevention and efficiency. However, by integrating comfort, dignity and safety in a single, observable framework, transfer evaluation is broadened to include emotional reassurance, communication quality, autonomy, privacy, trust and organizational conditions.

The findings support relational and sociotechnical perspectives on healthcare. Participants described comfort, dignity and safety as emerging from interactions between individuals, technology and care environments, rather than as inherent properties of equipment. This is consistent with relational care theories (e.g. Latimer, 2018; Mol, 2008; Tranvåg et al., 2013; Tronto, 1993) and sociotechnical models such as HTO and SEIPS (e.g. Carayon et al., 2006, 2020; Holden et al., 2013; Karltun et al., 2017). The causal pathways identified in Phase 1 - from communication to trust, reduced anxiety, comfort, cooperation and perceived safety - suggest that improvements in one area can enhance others. Conversely, disruptions in communication, trust, staffing or organizational support may affect several dimensions simultaneously. Unlike SEIPS, which primarily explains the influence of work systems on outcomes, and HTO models, which emphasize system performance, the present framework places the lived experience of transfer recipients at the centre of evaluation.

### Interest Holders’ Appraisal of the Framework

Interest holders considered all three domains relevant. Safety received the strongest and most consistent support, which is unsurprising given the central place of injury prevention and risk management in transfer practice. Comfort also received strong support. This suggests that interest holders see transfer quality as extending beyond the prevention of physical harm to include reassurance, predictability and trust. Comfort and safety were also the most central concepts in the Phase 1 pathways. Their strong ratings are therefore consistent with the relational structure identified in Phase 1, although the pathways themselves were not rated.

In contrast, dignity showed greater variability across the different indicators. The qualitative findings shed light on this pattern. Participants repeatedly described clinical situations in which it was more challenging to implement dignity-related practices, particularly when safety concerns, cognitive impairment, staffing limitations, environmental constraints or competing care priorities were present (Evans et al., 2018; Jakobsen & Sørlie, 2010; Manthorpe et al., 2010). Similar tensions emerged in discussions about autonomy versus safety, documentation requirements versus feasibility, and individual preferences versus organizational realities.

Several explanations are possible. Firstly, dignity appears to be more difficult to standardize than physical comfort or safety. Its indicators (privacy, decisional autonomy and communication quality) are enacted in moment-to-moment interactions and depend on the resident, the staff member and the situation. In contrast, physical safety indicators can be linked to equipment and procedures. Secondly, dignity-related practices compete with other priorities in institutional care, where risk management and limited resources can restrict privacy and autonomy, for instance when autonomy is overridden to ensure physical safety. Thirdly, dignity is conceptually multifaceted and negotiated in interaction (Jacobson, 2007), and its operationalization is particularly uncertain for residents with advanced cognitive impairment, for whom consent-based approaches were considered problematic (Manthorpe et al., 2010). Finally, different interest-holder groups may value dignity differently, and the small sample size, coupled with the unequal representation of residents and family caregivers, prevents us from distinguishing genuine disagreement from role-specific experience. As all dignity indicators met the predefined endorsement criteria (e.g. decisional autonomy: median 8.5, IQR 2.0), this pattern is more consistent with context-dependent implementation than doubt about the relevance of dignity. However, the present data cannot confirm this.

### Practical Implications

The qualitative appraisal findings suggest several practical applications for the framework.

### Clinical Practice and Training

Participants consistently emphasized the importance of communication, emotional reassurance and behaviours that preserve autonomy and dignity during transfers. These findings suggest that the framework could encourage clinicians to adopt a more holistic approach to care during transfers by incorporating the relational aspects of practice into their evaluations. In particular, the endorsed indicators of the framework could be translated into three practical tools. For example, a brief pre-transfer checklist could prompt staff to confirm that the resident has been informed of the procedure and has given their consent (decisional autonomy and communication quality), that privacy measures are in place (privacy and intimacy), and that the equipment and sling are properly fitted (physical safety). Communication prompts, such as short scripts for explaining each step, checking readiness and inviting the resident to pause or adjust the pace, could support emotional comfort, autonomy and emotional safety. Comfort assessment tools, such as brief observational or self-report checks of pain, positioning and signs of distress before, during and after transfers, could support physical and emotional comfort, particularly for residents who cannot self-report. Comfort theory (Kolcaba, 2003) and an existing observational scale of interaction during transfers in dementia care (Thunborg et al., 2015) could provide a basis for these tools. These tools would require local development and testing before routine use.

Healthcare professionals highlighted the need for competency-based training, communication skills, conflict-resolution strategies, and person-centred approaches to transfer care. The framework may therefore provide a useful structure for educational initiatives that address both technical competence and relational aspects of technology-assisted transfers.

### Organizational Leadership and Quality Improvement

Clinicians and frontline staff (8 of 12 respondents), together with managers and organizational leaders (7 of 12), were most frequently identified as the framework’s primary users. Participants repeatedly noted that the ability of frontline staff to provide person-centered transfers is influenced by staffing levels, workload, equipment readiness, leadership engagement and resource allocation. While the literature on staffing and quality of care in long-term care is inconsistent (Backhaus et al., 2014; Spilsbury et al., 2011), equipment availability has been linked to greater lift use and more positive perceptions of patient comfort and safety (Lee & Rempel, 2020). Leaders could implement the framework through three types of measures. First, audit indicators could track whether explanation, consent, and privacy were provided for sampled transfers and be reviewed alongside incident data. Training benchmarks could require competency-based verification of communication, dignity-preserving practices and equipment use, rather than passive training as recommended by participants. Equipment management metrics could include battery charging and sling inspection logs, equipment availability at the point of care and time taken for repairs, thereby addressing the problems with equipment readiness that participants described. These findings suggest that, in addition to individual clinical competence, organizational support will be required for the successful implementation of the framework.

Participants’ comments also suggest adaptations that could make the indicators more feasible, such as documentation triggered by a change in status rather than before every transfer (IH03, IH09), continuity of familiar staff, and communication of each resident’s best practices across shifts (IH05, IH12). Other suggestions include paying more attention to sling design and fit, for example by using chest straps for thin and frail residents (IH12). Residents in Phase 1 described eye contact as a way of maintaining dignity during suspension. However, it was deemed challenging to maintain eye contact throughout a transfer while monitoring the equipment and landing place (IH04, IH05, IH09, IH10, IH13). Therefore, this indicator may require reformulation to include attentive visual contact at key moments. This is consistent with the ratings: eye contact was the only candidate indicator with a median below 7 (Supplementary File 2). Family caregivers and staff alike requested that the framework address floor lifts after falls and devices used outside the surveyed transfers.

### Dementia Care and Care Transitions

Interest holders identified important challenges relating to advanced cognitive impairment and transitions between care settings. Participants questioned how concepts such as autonomy, communication and informed decision-making should be implemented when residents experience significant cognitive decline. Similar concerns arise in dementia research, where assent and dissent procedures are employed when capacity to consent is limited (Black et al., 2010), and where discomfort and resistance during transfers have been demonstrated to be dependent on how caregivers communicate and adapt their actions (Belzil & Vézina, 2015; Lagerlund et al., 2022; Wångblad et al., 2009). One resident also commented on arrangements for returning to long-term care after a hospital stay. This may reflect a broader interpretation of ’transfer’ than that of a technology-assisted lift. The term should be defined in future versions of the instrument. Transitional care is nonetheless a recognized concern (Coleman, 2003). These findings suggest that future implementation efforts should consider adapting the framework for cognitively vulnerable populations and transitional care contexts. Evaluation standards for these populations may need to be resident-centered and combine observational indicators of comfort and distress with input from family caregivers and substitute decision-makers, rather than relying on self-report alone, as recommended by family participants.

### Technology Evaluation and Procurement

The framework could complement existing evaluations of the usability and acceptability of assistive technologies. These evaluations emphasize user experience and the meaningful use of technology in real-world contexts (Mitzner et al., 2018). The framework’s indicators could inform user experience criteria when evaluating and selecting transfer technologies. For example, they could assess whether a device or sling allows staff to explain each step, protect privacy and bodily exposure, accommodate resident preferences, and foster trust. The indicators could also establish resident-centered evaluation standards, in which residents’ and families’ experiences are assessed alongside technical performance and injury-prevention outcomes.

### Strengths and Limitations

This study has several notable strengths.

Firstly, a sequential exploratory mixed-methods design was employed, integrating qualitative framework development with subsequent interest-holder appraisal (Creswell & Plano Clark, 2018; Fetters et al., 2013). This approach allowed the study to progress from identifying isolated concepts to developing a coherent relational framework based on the experiences of individuals directly involved in technology-assisted transfers. Secondly, the framework was derived from extensive qualitative research with older adults and healthcare professionals and was then appraised by interest holders, which provided initial support for the relevance and applicability of its domains and sub-dimensions.

Third, reflexive thematic analysis was used to identify the individual dimensions of comfort, dignity and safety, and the relationships between them, as illustrated in a relational pathway diagram. This represents an important contribution to a field in which these concepts have traditionally been examined separately, offering a more comprehensive understanding of transfer experiences.

Finally, qualitative feedback collected during the appraisal phase enhanced the framework’s practical relevance by highlighting implementation challenges, contextual variability and tensions influencing technology-assisted transfers in real-world settings.

Despite these strengths, a number of limitations should be acknowledged.

Firstly, despite efforts to recruit a diverse range of interest holders, residents and family caregivers were underrepresented compared to healthcare professionals. As older adults are the main recipients of technology-assisted transfers, and as family caregivers can provide valuable insights into autonomy, dignity and quality of care, their perspectives may not have been adequately represented in the appraisal process.

Secondly, participants were recruited from a limited number of healthcare settings within a single geographical region. While the sample included individuals with diverse professional backgrounds and varying levels of experience, the findings may not fully reflect the realities of different healthcare systems, organizational structures or models of care.

Thirdly, the interest-holder appraisal phase consisted of a single survey. This choice was made because of time constraints. Although it minimized participant burden, it limited opportunities for participants to reconsider their responses following structured feedback.

Fourthly, issues identified through participant feedback, such as tensions between autonomy and safety (Evans et al., 2018; Mortensen et al., 2024), staffing constraints, the burden of documentation, and cognitive impairment, suggest that some indicators may be highly context-dependent. While these findings reinforce the relational nature of the framework, they also suggest that successful implementation may require adaptation to specific organizational environments and resident populations.

Fifthly, the framework was appraised based on participants’ judgements of relevance and applicability rather than observed transfer outcomes. Consequently, the relationships among comfort, dignity and safety remain conceptual and require empirical testing. The present results do not establish construct validity, reliability or predictive value. Additionally, the agreement thresholds were adapted from Delphi study practice rather than being established for single-round appraisal surveys, meaning that different thresholds could classify some indicators differently.

Sixthly, as most of the appraisal participants (13 out of 14) were recruited from within a single long-term care organization, the organization’s culture may have influenced the participants’ perceptions of the quality of transfers and the relevance of the framework.

Seventhly, the relational pathway diagram (Figure 1) is an interpretive illustration created by the research team drawn from the thematic findings. Although it borrows the notation of causal loop diagrams, it was not constructed using formal system dynamics procedures. Its variables were not reviewed with participants, and it was not used to test system behaviour. Therefore, its feedback loops should be read as hypotheses for future testing rather than established mechanisms.

Eighthly, the survey instrument had features that may have affected the responses given. Several items overlapped (for example, documentation of who decided and why appears in two items, as do recording and eliciting preferences); the term “transfer” was not defined; and one resident appears to have interpreted it as moving between long-term care and hospital, which may have influenced that participant’s ratings. Item-level comments were mostly provided by participants who chose to write them, and the family caregiver’s supplementary note was treated as an additional comment.

Ninthly, only the domains and indicators were rated. The environmental and personal factors, and the implementation tensions, shown in Figure 4, were identified in the qualitative data and open-ended comments, and were not rated; therefore, they should be considered as hypotheses for future work. Additionally, Phase 1 did not include residents with cognitive impairment, as the study was not designed to adapt its consent and data collection methods to them, and included only English-speaking participants. Therefore, the framework reflects the experience of residents who were able to report on their own experience. Family caregivers only raised concerns about residents with dementia in Phase 2, and the framework has not yet been tested on this population.

## Future Directions

Four directions follow from this study. First, the seven sub-dimensions and their indicators provide a basis for developing measurement tools, whose psychometric properties and usefulness for quality improvement will need to be examined. Second, the relationships among comfort, dignity and safety should be tested with observed transfers rather than participants’ judgements. Third, dignity-related indicators, particularly autonomy, privacy and communication, need further work for residents with cognitive impairment, with methods adapted to consent and communication. Fourth, larger multicentre studies involving more residents, family caregivers and organizational leaders, in settings such as home care, rehabilitation and acute care, could examine the transferability of the framework across organizational contexts.

Beyond evaluation, the framework could inform clinical decision-making and promote person-centred transfer practices. Ultimately, this work contributes to the recognition that technology-assisted transfers should be evaluated in terms of both their technical performance and the relational experiences of comfort, dignity and safety that they facilitate.

## Conclusion

This study developed a relational framework for evaluating technology-assisted transfers in older adults and found that interest holders considered its domains and sub-dimensions relevant.

The framework identifies indicators supported by interest holders and organized around three interconnected domains: comfort, dignity, and safety. By incorporating relational, emotional, physical and organizational aspects of transfer experiences, the framework establishes a conceptual basis for the development of future measurements, educational initiatives, technology evaluations and quality improvement efforts.

The framework offers an initial description of how comfort, dignity, and safety interact during technology-assisted transfers. Future research should test the framework in different care settings, examine its psychometric properties, and investigate its usefulness in evaluating transfer practices and technologies.

## Data Availability

All data produced in the present work are contained in the manuscript.

